# Accelerated Neuromodulation Therapy and Neurocomputational Biomarkers in Individuals at Clinical High Risk for Psychosis: Protocol for A Pilot Study

**DOI:** 10.64898/2026.12.14.26370464

**Authors:** Chiara Nostro, Olivier Roy, Stéphane Potvin, Ashley Choucroun, Katherine Picard, Samaneh Roghani Zanjani, Tihare Zamorano, Deven Parekh, Mariza Markessinis, Timothy Friesen, Kian Godhwani, Katie Lavigne, Andreea Diaconescu, Martin Lepage, Albert Powers, Jai Shah, Elissa Zavaglia, David Benrimoh

## Abstract

**Background:** No clinically validated treatment exists for the Clinical High Risk for Psychosis (CHR-P) state. These patients present with attenuated psychotic symptoms, as well as high rates of affective symptoms. Repetitive transcranial magnetic stimulation (rTMS) targeting the left dorsolateral prefrontal cortex, effective in depression and negative symptoms in psychosis, may be a promising candidate for a low side-effect burden early intervention. Given the variable incidence of psychosis conversion, and long latency to psychosis onset, trials may benefit from assessing biomarkers of treatment response, such as neurocomputational and digital markers.

**Methods:** In this pilot randomized, patient-rater-and-treater-blinded, placebo-controlled study, forty CHR-P participants (aged 18–34) will be randomized 1:1 to active accelerated iTBS or sham stimulation to the left dorsolateral prefrontal cortex (10 daily sessions over 5 days; 90,000 pulses total; 110% resting motor threshold). Assessments at baseline, during treatment, and at 1-week, 1-month, and 3-month follow-ups include clinical scales, a cognitive battery, and four computational tasks (Affective Conditioned Hallucinations, Social Appraisal, Beads, Prisoner’s Dilemma). Digital phenotyping includes Fitbit, smartphone application, and speech analysis.

**Results:** Primary outcomes are safety, feasibility, and tolerability. Secondary outcomes include change in neurocomputational biomarkers (prior weighting on the Conditioned Hallucinations task; perceived environmental volatility on Social Appraisal) and in depressive symptoms. Exploratory outcomes include attenuated psychotic symptoms, anxiety and real-world functioning captured through digital phenotyping.

**Conclusions:** This pilot study will provide data on the feasibility and safety of accelerated iTBS in CHR-P and on preliminary biomarkers of treatment response, informing the design of larger efficacy trials.

## 1. Introduction

Psychosis is increasingly conceptualized as a dimensional condition extending from non-pathological experiences to full-threshold clinical syndromes (Minichino et al., 2025; van Os et al., 2009), typically preceded by early, non-specific symptoms progressively interfering with functioning (Yung & McGorry, 1996). The at-risk mental state (ARMS) construct was introduced to identify individuals in this intermediate phase (McGorry et al., 2003; Yung & McGorry, 1996) and has since been operationalized through the clinical high risk for psychosis (CHR-P) framework: adolescents and young adults presenting attenuated psychotic symptoms, brief intermittent psychotic episodes, or a genetic vulnerability with functional decline (Fusar-Poli et al., 2013) identified using structured instruments such as the Structured Interview for Psychosis-Risk Syndromes (SIPS) (Addington et al., 2024; McGlashan et al., 2014). Decline in social and role functioning (Cornblatt et al., 2012), negative symptoms, cognitive difficulties (Lipkovich et al., 2009; Wood et al., 2007), and affective symptoms (Nieman & McGorry, 2015) are also common. Approximately 20% of individuals meeting CHR criteria convert to psychosis within one year and 25% within three years, with risk persisting beyond four years (Salazar de Pablo et al., 2021), although transition rates vary with age and operational definitions (Fusar-Poli et al., 2012). Many who do not transition experience persistent subthreshold symptoms or functional impairment (Su et al., 2025), underscoring the need for objective biomarkers of illness trajectory.

Early identification of CHR-P is intended to enable interventions aimed at reducing symptom severity and delaying or preventing full-threshold psychosis (Fusar-Poli et al., 2012; M. Taylor & Perera, 2015). Yet a recent umbrella review found no significant effects of specific preventive strategies - including CBT, family-focused therapy, antipsychotics, and omega-3 fatty acids - relative to control conditions (Minichino et al., 2025), highlighting the need for innovative, stratified treatment approaches. In a predominantly young population, any treatment must be safe and well-tolerated, have a low side-effect burden, (McGorry et al., 2009; Schmidt et al., 2015)and, given challenges with treatment adherence, require limited commitment (Kim et al., 2012; E. Robson & Greenwood, 2022).

Against this background, repetitive transcranial magnetic stimulation (rTMS) represents a promising candidate, given its favorable safety and tolerability profile (Lefaucheur et al., 2020; Rossi et al., 2009, 2021) including with accelerated protocols (Huang et al., 2005; Rossi et al., 2021), although systematic evaluation in CHR-P remains limited (Tang et al., 2014). In schizophrenia a meta-analysis of 57 studies (n = 2633) found a significant effect of rTMS on negative symptoms versus sham (SMD = 0.41), particularly with left dorsolateral prefrontal cortex (LDLPFC) targeting and higher-frequency protocols (Lorentzen et al., 2022), without exacerbation of positive symptoms or increase in serious adverse events (Blyth et al., 2025; Rossi et al., 2021). This evidence does not directly transfer to CHR-P, where there is a lower rate of antipsychotic treatment; safety, feasibility, and efficacy must therefore be established in this population.

Intermittent theta burst stimulation (iTBS) enables shorter sessions and more intensive treatment regimens (Blumberger et al., 2018; Cole et al., 2020; Huang et al., 2005), allowing multiple daily sessions that compress treatment into consecutive days, as demonstrated by Stanford Neuromodulation Therapy (SNT) (Cole et al., 2020, 2022). Such condensed protocols may reduce treatment burden and dropout risk in young adults, though this remains to be demonstrated in CHR-P. LDLPFC rTMS is a reliable treatment for depressive symptoms in adolescents and young adults (Zhao et al., 2023), which is particularly relevant given the high burden of affective symptoms in CHR-P (Fusar-Poli et al., 2014; Solmi et al., 2023): comorbid mood disorder prevalence is around 40–41% (Catalan et al., 2021; Fusar-Poli et al., 2014), and in the international AMP-SCZ cohort (Wannan et al., 2024) 49.9% of CHR-P participants met criteria for major depressive disorder at baseline compared to 12.6% of matched controls (Addington et al., 2025). Anxiety is also highly prevalent, and rTMS targeting the DLPFC has shown efficacy in reducing anxiety symptoms, both as a primary disorder and as a comorbid feature of depression (Chen et al., 2019; Rodrigues et al., 2019). Work from our group has linked affective symptoms to psychotic symptom development, showing that stress increases computational parameters associated with hallucinations in CHR-P and first-episode psychosis (FEP) patients (Benrimoh et al., 2025; Friesen et al., 2025). Negative affectivity and related stress sensitivity in the prodrome may thus be an important treatment target. Supporting this, high-frequency LDLPFC rTMS may modulate HPA-axis stress responses and post-stress recovery (Baeken et al., 2014; Wang et al., 2023).

We therefore hypothesize that rTMS targeting depressive symptoms may reduce the intensity of psychotic symptoms at onset; if affective symptoms play a role in psychosis onset, the timing of conversion may also be impacted. However, the long time to psychosis onset and low conversion rates (Salazar de Pablo et al., 2021) mean that such a study would need to be large and therefore would require preliminary mechanistic or efficacy data. As such, beyond standard clinical measures, we aim to determine whether treatment-related improvement is reflected in a neurocomputational task battery sensitive to psychotic and affective symptomatology, and in real-world patterns - sleep-wake cycles, activity levels, and social interaction - previously associated with psychotic and depressive symptoms (Aledavood et al., 2017; Barnett et al., 2018) and captured through multimodal digital phenotyping (Onnela & Rauch, 2016). This approach may identify candidate biomarkers which change before clinical endpoints are observable, while prioritizing informative, reliably collected variables (Onnela & Rauch, 2016; Torous et al., 2019). In addition, multimodal integration may improve reliability and predictive performance (Dagum, 2018; Torous et al., 2019). Consistent changes across modalities (rationales for each detailed in Section 2.4 and Supplementary Materials 3) would support their utility as candidate biomarkers of treatment response in CHR-P.

Taken together, this study integrates neuromodulation with neurocomputational assessment and multimodal digital phenotyping in CHR-P. It is not designed to establish definitive treatment efficacy, but rather to examine the feasibility, acceptability and safety of accelerated LDLPFC iTBS, and to explore whether candidate digital and neurocomputational biomarkers show preliminary sensitivity to treatment informing outcome selection and design of future, adequately powered trials.

The study received ethical approval from the Research Ethics Board of the CIUSSS de l’Ouest-de-l’Île-de-Montréal (ID: 2026-1387) and is registered on ClinicalTrials.gov (NCT07786714).

## 2. Methods

### 2.1 Design, Setting and Participants

This is a randomized, patient-rater-and-treater-blinded, placebo-controlled pilot study designed to evaluate the feasibility, safety, and preliminary efficacy of accelerated intermittent theta burst stimulation (iTBS) in individuals at Clinical High Risk for Psychosis (CHR-P), and to assess the sensitivity of a battery of neurocomputational and digital biomarkers to treatment-related changes. The study will be conducted at the Douglas Mental Health University Institute (McGill University, Montréal), has received local Research Ethics Board approval, and is conducted in accordance with the Tri-Council Policy Statement and the Declaration of Helsinki. Participants will be recruited through the Clinic for Assessment of Youth at Risk (CAYR), via clinician referral or self-referral. Eligible participants are aged 18–34 years and meet criteria for Clinical High Risk for Psychosis (CHR-P), as defined by the Structured interview for psychosis-risk syndromes (SIPS) (Addington et al., 2024; McGlashan et al., 2014). Use of substances other than cannabis, tobacco, and alcohol not meeting use disorder criteria during the treatment week is exclusionary, to ensure the validity of motor threshold calculations and participant safety; affected participants may re-attempt treatment if they can maintain abstinence and will be offered referral to addiction services. Acute intoxication (including cannabis) or withdrawal identified before a session will preclude that session. Full inclusion and exclusion criteria are presented in Table 1.

**Table 1.**
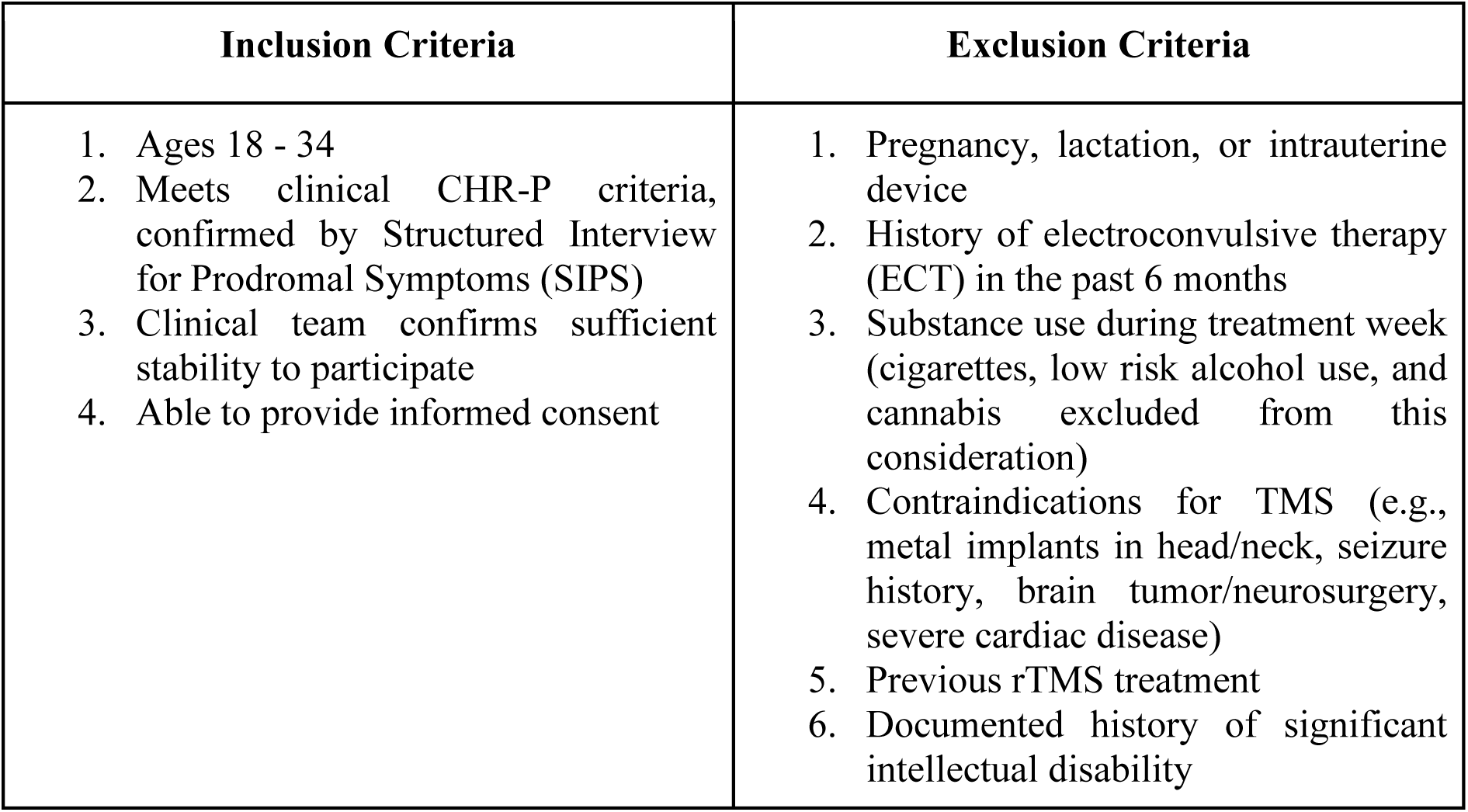
Inclusion and exclusion criteria.

### 2.2 Groups and Randomization

Forty participants will be randomized in a 1:1 ratio (20 per arm) into two parallel arms: (1) active accelerated iTBS to the LDLPFC, using standardized scalp-based coordinates (neuronavigation, while it could improve outcomes (J. Taylor et al., 2025), is not used due to funding limitations and the lack of specific targets in LDLPFC); and (2) sham stimulation using the same device setup without active stimulation delivery. The allocation will be conducted and maintained through a secure electronic randomization system (REDCap) operated by a team member who does not provide treatment or assessment. Participants will be blind to group allocation. Raters will be blind to the allocation group. Treaters will be blind to the treatment arm; this is achieved through device-integrated blinding (MagVenture Cool B65 AP coil). To assist blinding, 2% lidocaine jelly will be applied topically to the stimulation site four times daily across both arms. Blinding integrity will be formally assessed: participants will be asked to guess their treatment allocation before and after each full treatment day and at each follow-up visit; treaters will complete a blinding assessment after each treatment day and course; raters will complete a blinding assessment after each rating session. Both patient groups will undergo an identical assessment schedule, comprising a baseline visit, five consecutive days of treatment, and follow-up evaluations at 1 week, 1 month, and 3 months post-treatment. Participants in the placebo arm will be offered access to active treatment following completion of the 3-month follow-up, provided a favorable safety and efficacy profile has been established, and will be followed for an additional 3-month period.

### 2.3 Treatment Procedures

#### Assessment battery

All participants will undergo a baseline assessment comprising clinical interviews, self- and clinician-rated questionnaires, a cognitive battery, and computerized behavioral tasks, prior to randomization.

##### Clinician-Administered Questionnaires

The Structured Interview for Psychosis-Risk Syndromes (SIPS) (McGlashan et al., 2014) and the Structured Clinical Interview for DSM Disorders (SCID) (First, 2015) are administered at baseline to confirm CHR-P status and identify comorbidities; the SIPS is repeated at 1-week, 1-month, and 3-month follow-ups to assess change in attenuated psychotic symptoms. Psychotic symptoms are assessed with the Positive and Negative Syndrome Scale (PANSS) (Kay et al., 1987) at baseline and at 1-week, 1-month, and 3-month follow-ups, while a shortened positive and negative symptom scale (SNAPSI) (Gopalakrishnan et al., 2021) is administered daily during the treatment week to monitor any symptom worsening. Depressive symptoms are assessed using the Montgomery–Åsberg Depression Rating Scale (MADRS) (Montgomery & Asberg, 1979) and functioning using the Social and Occupational Functioning Assessment Scale (SOFAS) (Goldman et al., 1992). Additional clinician-rated measures (SAPS, SANS, ESRS) are described in Supplementary Material 1.

##### Self-report Questionnaires

Depressive symptoms are additionally self-rated with the Quick Inventory of Depressive Symptomatology – Self Report (QIDS) (Rush et al., 2003), completed daily during treatment and at each follow-up. Further self-report measures of depression and anxiety, as well as baseline measures selected to characterize clinically and psychosocially relevant factors that may act as confounders, moderators, or correlates of treatment response, are detailed in Supplementary Material 1.

#### Stimulation parameters

After randomization, motor threshold (MT) will be determined by a trained treater using the PEST algorithm (Koponen & Peterchev, 2022; Mishory et al., 2004). Active iTBS will be delivered to the LDLPFC using standard BEAMF3 (Beam et al., 2009) scalp-based coordinates. In the present study, we adopt an accelerated iTBS schedule delivered over five consecutive days, with a stimulation frequency comparable to SNT, but without fMRI-guided targeting, reflecting the pilot nature and funding constraints of this early-phase study. Stimulation will be delivered using a MagVenture MagPro X100 stimulator with Cool-B65 A/P coil. Participants will receive 10 daily sessions of intermittent Theta Burst Stimulation (iTBS) (each session: 60 trains of 10 bursts of three pulses at 50 Hz, delivered every 200 ms (5 Hz), with an 8-second intertrain interval), delivering 18,000 pulses per day over 5 consecutive days (90,000 pulses total) (Cole et al., 2020, 2022). Treatment will be delivered at 110% of resting motor threshold (Kumar et al., 2020).

##### Tolerability and feasibility adaptations

Tolerability is managed through several avenues. First, we employ within-session intensity ramping (starting up to 20% MSO below target). Second for each patient the schedule is somewhat flexible, allowing patients to move sessions if needed as long as they are completed within 2 weeks of treatment start. Finally, if consistent patterns emerge demonstrating that 10 sessions per day is too intense for this population, the number of daily sessions may be reduced and moved to the second week; this is decided after a review of each batch of 5 participants. Full adaptation and protocol deviation procedures are detailed in Supplementary Material section 4.

#### Computational Tasks (See Supplementary Material 2)

*Cognitive Battery* A computerized cognitive battery (Thibaudeau E., Sauve G., Lavigne K., Raucher-Chéné D., 2023) based on the MATRICS framework, assessing sustained attention, processing speed, verbal fluency, working memory, verbal memory, and executive function, will be administered at baseline and at each follow-up.

##### Computer Tasks

Four computerized behavioral tasks, targeting information-processing mechanisms underlying hallucinations and delusions, will be administered at the same timepoints: the Affective Conditioned Hallucinations task, indexing perceptual priors underlying hallucinations (Friesen et al., 2025; Powers et al., 2017); the Beads task, assessing probabilistic reasoning and the jumping-to-conclusions bias associated with delusions (Dudley et al., 2016); and the Social Appraisal (Diaconescu et al., 2020) and Prisoner’s Dilemma (S. E. Robson et al., 2020) tasks, assessing social inference, which has been associated with delusions and negative symptoms (Hauke, 2023). Performance on three of them is modeled using the Hierarchical Gaussian Filter (HGF) (Mathys et al., 2014) to derive individual-level parameters of information processing. During the task battery, heart rate and galvanic skin response will be recorded using the BIOPAC sensor to index stress responsivity. Full descriptions of the tasks and physiological monitoring are provided in Supplementary Material 2.

#### Digital phenotyping

This study incorporates several complementary passive and active digital phenotyping measures - wearable, smartphone-based, and speech-based - to capture circadian, behavioral, social, and affective domains relevant to the CHR-P population. Given that LDLPFC iTBS is expected to improve depressive and negative symptoms, we hypothesize that treatment-related clinical improvement will be accompanied by corresponding changes across these complementary domains. This expectation is grounded in the substantial overlap between negative and depressive symptomatology in CHR-P youth - negative symptoms are highly prevalent in this population (Salazar de Pablo et al. 2023) and are closely intertwined with depressive and anxiety symptoms (Lo Buglio et al. 2022) - together with neuromodulation studies in depression that have reported treatment-related changes in several of these same behavioral, physiological, and digital domains. Modality-specific hypotheses are outlined in Section 2.4, with their full rationale provided in Supplementary Material 3.

Fitbit and mindLAMP data are collected continuously from at least two weeks prior to treatment, to establish an individual pre-intervention baseline, through the treatment week and follow-up period, while speech samples are collected using the Québec Speech Bank protocol; full descriptions of each instrument are provided in Supplementary Material 3. Fig. 1

**Figure 1.**
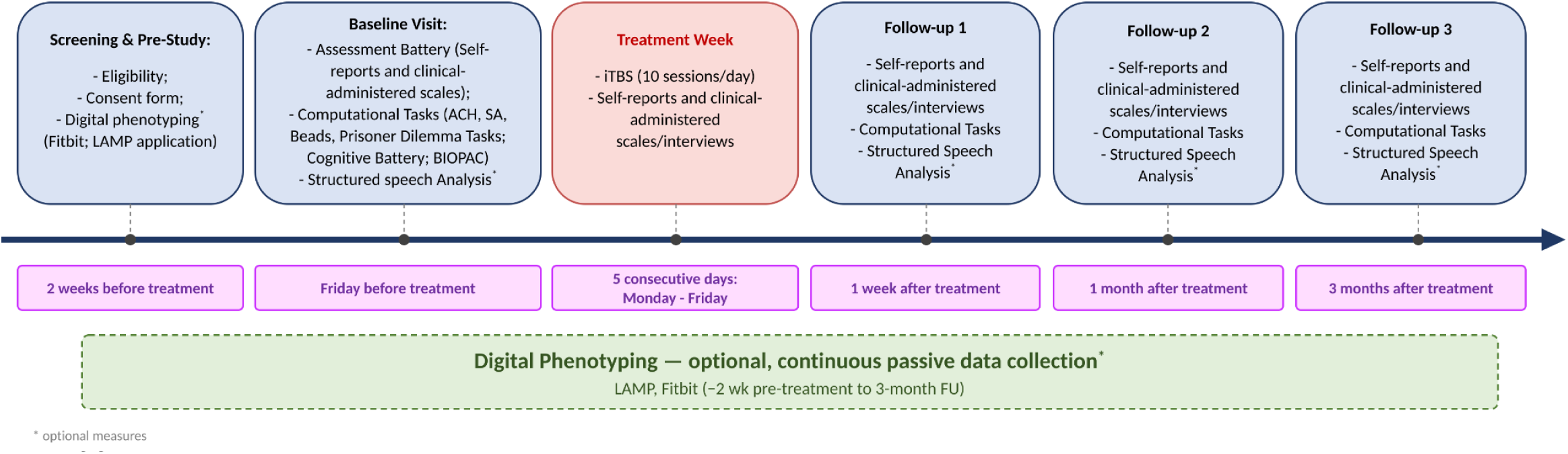
Data collection timeline

### 2.4 Outcomes

Given the pilot nature of this study, the primary outcomes are safety, feasibility, acceptability and tolerability of accelerated iTBS in the CHR-P population, assessed through treatment acceptability (proportion of approached patients who accept treatment), treatment initiation (proportion of consenting patients who begin treatment), treatment adherence (number of sessions completed per patient), treatment completion (proportion of patients who initiate treatment and complete it, with an expected completion rate of ~80% based on prior work at the Douglas), and treatment safety and tolerability assessed via end-of-treatment quantitative questionnaire and qualitative interview, and adverse and serious adverse event rates. Consultation with clinical services will also be carried out in order to determine the long-term feasibility of the protocol and any need for modifications. Adverse events, including standard rTMS-related events (fatigue, scalp pain, headache) and potential worsening of psychiatric symptoms, will be systematically recorded through daily clinical ratings and structured interviews at each follow-up; serious adverse events, including seizures, hospitalization or emergent suicidality, will be monitored throughout, and descriptive statistics will be provided for all adverse and serious adverse events.

Secondary outcomes include the sensitivity of neurocomputational biomarkers to treatment and the effect of iTBS on depressive symptoms. Neurocomputational biomarkers will be derived from four computerized behavioral tasks (Affective Conditioned Hallucinations, Social Appraisal, Beads, and Prisoner’s Dilemma), modeled using the Hierarchical Gaussian Filter (HGF) to generate individual-level parameters indexing information-processing changes relevant to psychosis (in particular relative prior weighting (conditioned hallucinations task (Benrimoh et al., 2023; Friesen et al., 2025)) and estimated environmental volatility (social appraisal task) (Diaconescu et al., 2020)). Depressive symptoms will be assessed using the Quick Inventory of Depressive Symptomatology (QIDS) and the Montgomery–Åsberg Depression Rating Scale (MADRS).

As exploratory outcomes, we will assess change in attenuated psychotic symptom severity, measured using SIPS positive symptom scores, from baseline to each follow-up timepoint; potential improvements in anxiety symptoms using the GAD-7 scale; and treatment-related change across multiple domains of real-world functioning captured through digital phenotyping, including physiological arousal and stress reactivity during task performance, sleep–wake regulation and activity levels, geolocation-based mobility, and social engagement patterns. Structured speech samples will additionally be evaluated for linguistic and prosodic features associated with thought disorder, negative symptoms, and affective disturbance. Based on the existing literature, several directional hypotheses can be proposed. SIPS positive symptom scores may decrease following treatment, consistent with the hypothesis that improvement in affective symptoms and stress sensitivity may attenuate psychotic symptom intensity (Benrimoh et al., 2025; Friesen et al., 2025); given the limited evidence for rTMS in CHR-P (Tang et al., 2014), this outcome is treated as exploratory. Anxiety symptoms (GAD-7) may also decrease following treatment, based on evidence suggesting that rTMS targeting the DLPFC can reduce anxiety symptoms both in primary anxiety disorders and as a comorbid feature of depression (Chen et al., 2019; Rodrigues et al., 2019), although this has not yet been examined in CHR-P populations.

Physiological arousal and stress reactivity during task performance (BIOPAC) are expected to decrease, reflecting improved emotion regulation and autonomic flexibility (Kimhy et al., 2012; Lee et al., 2023); sleep–wake regulation and activity levels (Fitbit) to shift toward more consolidated sleep and increased daytime activity (Ali et al., 2023); geolocation-based mobility and social engagement (mindLAMP) to increase, reflecting reduced social withdrawal (Barnett et al., 2018; Henson et al., 2020). Speech outcomes are treated as exploratory, as no treatment studies linking LDLPFC stimulation or comparable neuromodulation to change in these specific speech metrics could be identified, although speech abnormalities have been associated with symptom severity in psychosis and CHR-P populations (Bedi et al., 2015; Corcoran et al., 2018; Cummins et al., 2015).

### 2.5 Sample Size Calculation

The sample size calculation was designed to detect between-group differences in depressive symptoms severity - a key secondary outcome - in order to ensure the trial yields a clinically interpretable effect size estimate that can directly inform the power calculation for a subsequent, adequately powered efficacy trial. Sample size was estimated using repeated measures ANOVA, accounting for within-time and between-group interactions from pre- to post-treatment. Assuming a moderate treatment effect consistent with prior rTMS studies in schizophrenia and depression (Koutsomitros et al., 2021; Lorentzen et al., 2022), a desired power of 80%, an alpha of 0.05, two groups, and pre-post repeated measures, the required sample size was estimated at 34 participants; this was rounded up to 40 (20 per arm), consistent with recommended sample sizes for early-phase pilot and feasibility trials (Julious, 2005; Lancaster et al., 2004).

### 2.6 Analysis

The main analysis of interest is feasibility, tracked using the acceptability, initiation, adherence, completion, and tolerability metrics defined in Section 2.4, alongside adverse and serious adverse event rates. Analyses will follow an intention-to-treat (ITT) principle, including all participants who received at least one treatment session and one post-baseline assessment; a secondary per-protocol analysis will exclude participants with major medication changes or significant protocol deviations. Clinical measures (SIPS, SANS, PANSS, SAPS, SOFAS, MADRS) will be analyzed using repeated measures ANOVA at each post-treatment timepoint (1 week, 1 month, 3 months), with group as a between-subjects factor and time as a within-subjects factor. A mixed-model repeated-measures (MMRM) approach will additionally be used to evaluate change in questionnaire scores across timepoints, with fixed effects for group, time, and their interaction, participant-level random intercepts, and covariates for baseline symptom severity, age, and sex.

HGF-derived parameters from the behavioral task battery will be compared between groups and between responders and non-responders at baseline, post-treatment, and across the pre-to-post interval. Sex will be balanced between groups by randomization and controlled for statistically if imbalance occurs; sociodemographic characteristics will be reviewed quarterly across study arms to monitor recruitment equity. Given the exploratory and optional nature of digital phenotyping measures, these data will be analyzed descriptively (e.g., completion rates, variability, missingness patterns) rather than through inferential statistical testing, in order to inform feasibility and the selection of candidate biomarkers for future adequately powered trials. In addition, the directional hypotheses outlined in Section 2.4 (e.g., increased activity and more consolidated sleep via Fitbit, increased mobility via mindLAMP, improved speech coherence) will be examined. Qualitative data derived from pre- and post-treatment interviews will be analyzed using inductive thematic analysis to identify common themes related to patient experience, engagement, and barriers to adherence (Crowe et al., 2015). Two pre-planned interim analyses - after the first 10 participants complete treatment and 3-month follow-up (blinded), and at 50% of planned enrollment (unblinded) - will assess feasibility, safety, and early efficacy signals to inform decisions on post-study access to active treatment for control participants. Interim analyses will be conducted by a designated researcher not involved in clinical ratings or treatment delivery, with results presented in aggregate to preserve blinding for the first analysis.

## 3. Discussion

This pilot study addresses a critical gap in CHR-P research: despite growing efforts to identify individuals at clinical high risk for psychosis, no intervention has yet been shown to reliably reduce, delay, or modify the onset of full-threshold psychosis in this population (Minichino et al., 2025), and new low-burden, well-tolerated treatments are urgently needed. By evaluating an accelerated iTBS protocol alongside a battery of neurocomputational and digital phenotyping measures, this study aims to establish the feasibility and safety of neuromodulation in CHR-P while identifying candidate biomarkers of treatment response - an essential step given the long and variable interval between CHR-P identification and potential transition to psychosis, which limits the utility of transition-to-psychosis as a proximal trial endpoint (Su et al., 2025).

This protocol integrates several design features adapted to the clinical and logistical realities of a CHR-P population. The accelerated, five-day iTBS schedule is intended to reduce longitudinal treatment burden relative to conventional multi-week rTMS protocols (Cole et al., 2020, 2022), which may be particularly relevant for young adults balancing academic, occupational, and social commitments. The pre-specified, stepwise review of daily session number allows the protocol to adapt to tolerability and staffing constraints while preserving total pulse dose. The concurrent collection of neurocomputational task-derived parameters and multimodal digital phenotyping data enables a multilevel, convergent approach to biomarker discovery that extends beyond symptom-based endpoints alone.

Several limitations should be acknowledged. As a small pilot study, this trial is not powered to detect definitive treatment efficacy, and findings should be interpreted as hypothesis-generating rather than confirmatory. Additionally, stimulation targeting will be performed using standard scalp-based coordinates (BEAMF3; (Beam et al., 2009)) rather than MRI-guided neuronavigation, reflecting the pilot nature and funding constraints of this early-phase study; this may result in increased inter-individual variability in the precise cortical target engaged, compared to protocols using individualized, image-guided targeting. Also, follow-up is limited to three months post-treatment, while the risk of transition to psychosis in CHR-P populations can persist beyond four years (Salazar de Pablo et al., 2021), meaning this study cannot speak to longer-term preventive effects.

Looking ahead, the results of this pilot will directly inform the design of future, adequately powered trials in CHR-P populations - including the selection of the most sensitive and scalable biomarkers, refinement of the accelerated stimulation schedule, and estimation of effect sizes for power calculations. If accelerated iTBS proves feasible, safe, and associated with changes in biomarker signals, this protocol could form the basis of a larger multisite trial evaluating its efficacy in delaying or preventing psychosis onset.

## Data Availability

No data were generated or analysed for this protocol manuscript. Data from the trial will be made available upon reasonable request to the corresponding author once the study is completed, in accordance with ethics approval.

## Acknowledgements

The authors would like to thank Dr. Lena Palaniyappan for his valuable advice on this work.

