## Supplementary Materials for "Accelerated Neuromodulation Therapy and Neurocomputational Biomarkers in Individuals at Clinical High Risk for Psychosis: Protocol for A Pilot Study"

#### SUPPLEMENTARY MATERIAL 1 - EVALUATION SCHEDULE

| Type of Evaluation | Evaluation | Prior Treatment | During Treatment | 1 week | Every 2 weeks after treatment | 1 Month | 3 Months |
| --- | --- | --- | --- | --- | --- | --- | --- |
| Pre-treatment Interview (Functional Baseline, Expectations and Engagement) | Pre-Treatment | x | | | | | |
| Computer evaluations and tasks | Behavioural Tasks | x | | x | | x | x |
| | Cognitive Battery | x | | x | | x | x |
| Questionnaires/ Clinical Scales | SES | x | | | | | |
| | SCID | x | | | | | |
| | ESRS | x | | | | | |
| | DAST/AUDIT | x | | x | | x | x |
| | SIPS | x | | x | | x | x |
| | SAPS/SANS | x | x | x | | x | x |
| | PANSS | x | | x | | x | x |
| | SOFAS | x | | x | | x | x |
| | SNAPSI | | x | | | | |
| | MADRS | x | x | x | | x | x |
| | QIDS | x | x | x | | x | x |
| | GAD-7 | x | | x | x | x | x |
| | PHQ-9 | x | | x | x | x | x |
| | WSAS | x | | | | x | x |

| | | | | | | | |
|---|---|---|---|---|---|---|---|
| | LEAS | x | | | | | |
| | SAPAS-SA | x | | | | | |
| | ACE | x | | | | | |
| | LEC-5 | x | | | | | |
| | Brief cope | x | | | | | x |
| Likert Scale for Acceptability, Tolerability, Perceived Benefit | | | | x | | | |
| Medical Records | | x | | | | x | x |
| Post-Treatment Experience Interview | | | | x | | x | x |

**Acronyms:**

- **SES (Socioeconomic Status)** (Hollingshead, 1975): Questionnaire about socioeconomic conditions, including education, employment, and family situation.
- **SCID (Structured Clinical Interview for DSM Disorders)** (First, 2015): Clinical interview used to confirm possible psychiatric diagnoses.
- **ESRS (Extrapyramidal Symptoms Rating Scale)** (Chouinard & Margolese, 2005): Scale used to assess possible medication-related movement side effects.
- **DAST / AUDIT** (Bohn et al., 1995; Skinner, 1982): Questionnaires about substance and alcohol use.
- **SIPS (Structured interview for psychosis-risk syndromes)** (McGlashan et al., 2014): Clinical interview used to assess experiences and symptoms associated with risk for psychosis.
- **SAPS / SANS** (Andreasen, 1989, 2018): Clinical scales used to assess psychotic symptoms and “negative” symptoms (such as reduced motivation or emotional expression).
- **PANSS (Positive and Negative Syndrome Scale)** (Kay et al., 1987): Clinical scale used to assess different psychological and psychotic symptoms.
- **SOFAS (Social and Occupational Functioning Assessment Scale)** (Goldman et al., 1992): Scale used to assess social, academic, and occupational functioning.
- **SNAPSI (Short Negative and Positive Symptoms Interview)** (Gopalakrishnan et al., 2021): Brief daily questionnaire assessing psychological and mood symptoms.

- **MADRS (Montgomery-Åsberg Depression Rating Scale)** (Montgomery & Asberg, 1979): Clinician-rated scale assessing the severity of depressive symptoms.
- **QIDS (Quick Inventory of Depressive Symptomatology)** (Rush et al., 2003): Questionnaire assessing depressive symptoms.
- **GAD-7 (Generalized Anxiety Disorder-7)** (Spitzer et al., 2006): Questionnaire assessing anxiety symptoms.
- **PHQ-9 (Patient Health Questionnaire-9)** (Kroenke et al., 2001): Questionnaire assessing depressive symptoms and their impact on daily life.
- **WSAS (Work and Social Adjustment Scale)** (Mundt et al., 2002): Questionnaire assessing the impact of symptoms on daily, social, academic, and work functioning.
- **LEAS (Level of Emotional Awareness Scale)** (Lane et al., 1990): Questionnaire assessing awareness and understanding of emotions.
- **SAPAS-SA (Standardized Assessment of Personality – Self-Administered)** (Germans et al., 2008): Brief screening questionnaire assessing personality traits.
- **ACE (Adverse Childhood Experiences)** (Felitti et al., 1998): Questionnaire about difficult or traumatic experiences during childhood.
- **LEC-5 (Life Events Checklist-5)** (Gray et al., 2004): Questionnaire about stressful or potentially traumatic life events.
- **Brief COPE** (Carver, 1997): Questionnaire assessing coping strategies used to deal with stress and challenges.

#### Rationale for additional measures

The ESRS is administered at baseline because some individuals in the CHR-P population may be prescribed low-dose antipsychotics; its inclusion ensures that extrapyramidal side effects are not mistakenly captured as negative symptoms. The SES, DAST/AUDIT, WSAS, SAPAS-SA, ACE, LEC-5, LEAS, and Brief COPE were selected to characterize clinically and psychosocially relevant factors that may act as confounders, moderators, or correlates of clinical presentation and treatment response.

### SUPPLEMENTARY MATERIAL 2 - BEHAVIOURAL TASKS AND COGNITIVE BATTERY

Four computerized behavioral tasks will be administered at the same timepoints: an affective variant of the Conditioned Hallucinations task (Friesen et al., 2025; Powers et al., 2017), interrupted by the Montreal Imaging Stress Task (Dedovic et al., 2005); a Social Appraisal task (Diaconescu et al., 2020; Hauke et al., 2023); the Beads task (Dudley et al., 2016); and a Prisoner's Dilemma task (Robson et al., 2020). Our group has developed these as brief, gamified tasks analyzed with computational models to yield individualized "digital biomarkers" of information processing relevant to psychosis, which correlate with symptom severity and differentiate individuals by hallucination or delusion severity (Benrimoh et al., 2025; Diaconescu et al., 2020; Dudley et al., 2016). Performance on the Conditioned Hallucinations, Social Appraisal, and Prisoner's Dilemma tasks is modeled using the Hierarchical Gaussian Filter (Mathys et al., 2014), yielding individual-level parameters of latent information processing correlated with symptom change (Powers et al., 2017)**.**

**Affective variant of the Conditioned Hallucinations (CH) task** (Powers et al., 2017)**.**

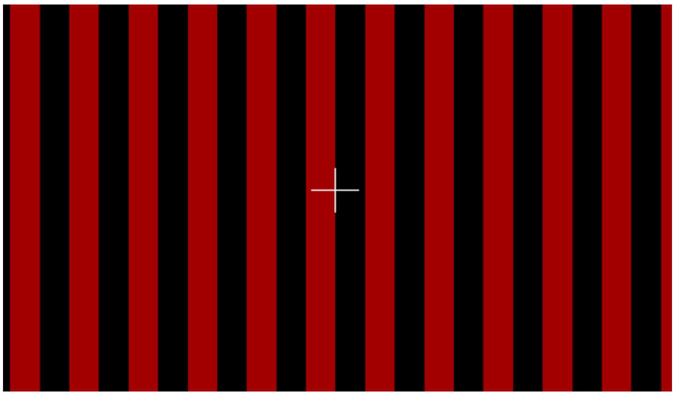

The novel computational task proposed builds on the well-validated conditioned hallucinations (CH) task developed by Dr. Powers, in which participants learn an association between a visual and auditory stimulus. Initially, the auditory stimulus is presented at a 75% detection threshold. As the task unfolds, the subject is progressively presented with trials in which the visual stimulus is presented but there is attenuated or absent auditory signal. When they report the auditory stimulus as being present when it is not, this is a conditioned hallucination. In the novel version of the task, the applicant has introduced an affective manipulation with the objective of determining the relationship between prior beliefs, sensory evidence, and affective state. The auditory stimulus is an affectively laden word (English: Negative: “bad”, “stress”; Positive: “good”, “joy”; Neutral nonsense words: “Mog”, “dob”; French: “mal”, “peur”; Positive: “bien”, “joie”; Neutral nonsense words: “Mog”, “dob”) selected from a database of words with known affective valences. Subjects will be randomized to a positive word, negative word, or a neutral word. They will then proceed with the CH task and learn the association between the word and a neutral visual stimulus. The task will then be interrupted by three minutes of the Montreal Imaging Stress Task (MIST)(Dedovic et al., 2005), an imaging-compatible task in which the subject performs mental math and

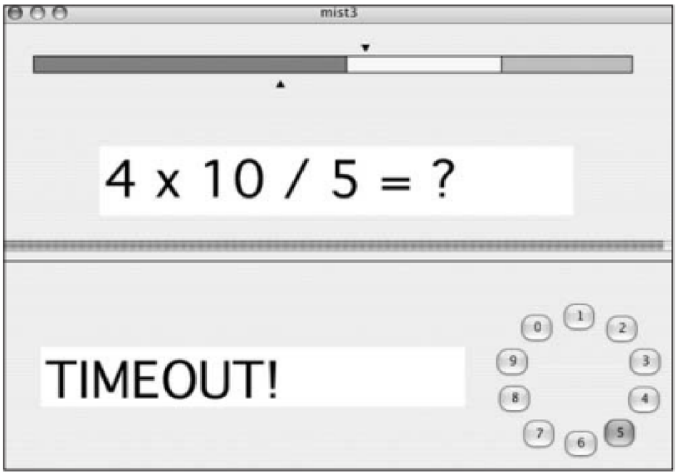

experiences social evaluation of their skills. In the figure to the side, a graphical user interface of the Montreal Imaging Stress Task (MIST) is shown: from top to bottom, the figure shows the performance indicators (top arrow = average performance, bottom arrow = individual subject’s performance), the mental arithmetic task, the progress bar reflecting the imposed time limit, the text field for feedback, and the rotary dial for the response submission. The MIST will be randomly set to the “control” (no time limit to respond to questions; neutral social evaluation) or stress (questions more difficult than the patient is capable of completing; negative social evaluation). After the manipulations, the subject will complete the remainder of the CH task. Development studies of this task have been approved in a previous protocol (REB: 2026-1321).

**Social appraisal (SA) task.** (Diaconescu et al., 2020)

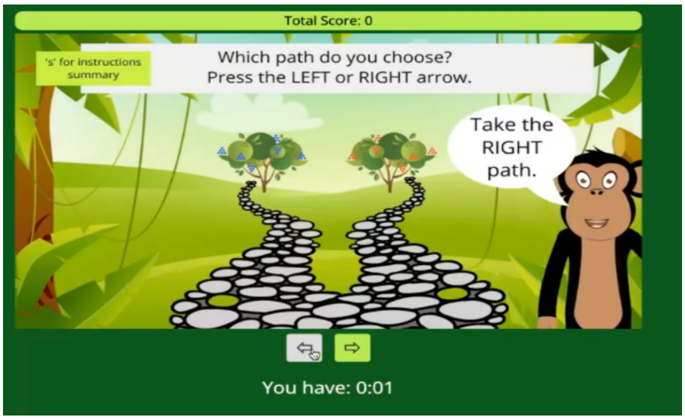


The SA task requires participants to predict the outcome of a binary lottery, receiving rewards for correct predictions. Participants are provided with a visual depiction of reward probabilities and a recommendation from a more informed advisor. Critically, the reliability of the advisor’s feedback changes throughout the task, requiring participants to infer the volatility of the advisor’s intentions and the trustworthiness of the advice.

**Beads Task.** (Dudley et al., 2016)

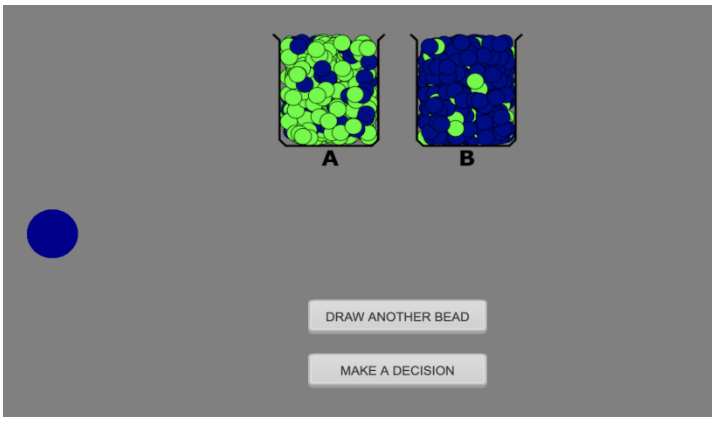


The user is shown two jars full of 100 colored beads where one jar will contain 85% beads in one color, and 15% beads in another color, while the other jar will contain colored beads in the opposite ratio. For each trial, one of the jars is randomly selected, but the user is not told which one. The computer randomly draws beads from the selected jar and the user must decide which jar the beads are drawn from. The user can choose to draw another bead until they are confident enough to make a decision, after which the next trial begins; 20 trials are done.

**Prisoner’s Dilemma Task.** (Robson et al., 2020)
It is a computerised task which measures social decision-making and changes in trust during social interaction. Participants were told they are logging on a shared network where they will play against anonymized players in real time. Opponent responses are in fact

pre-programmed in the task. Belief in the existence of the network was assessed with a slider at the end of the task. Participants are asked to play the prisoner’s dilemma with three opponents, two ‘real’ players and one ‘computer’ opponent to share a certain amount of points. During each round, participants were asked to decide whether to cooperate or compete with the other player, thinking the other opponent was doing the same.

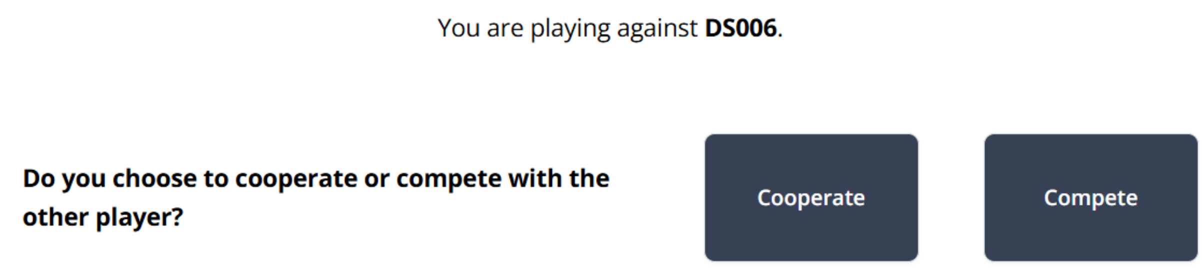


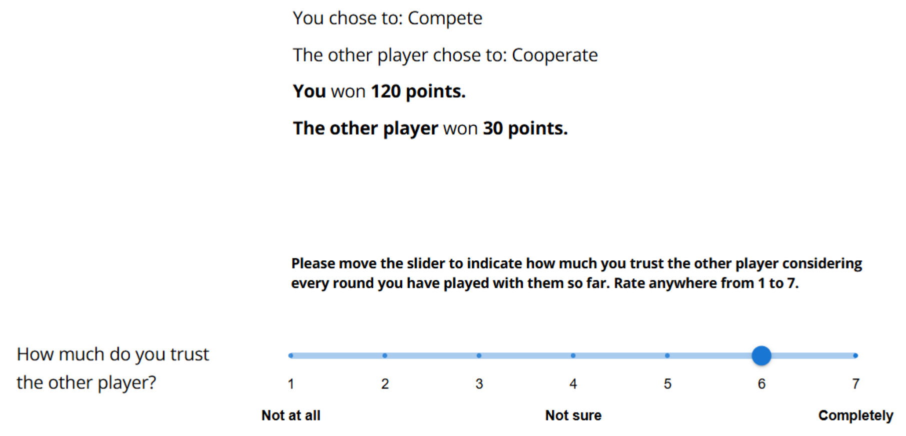


They would then receive feedback on the opponent’s decision, before giving a confidence rating on how trustworthy they think the opponent is, using a slider.

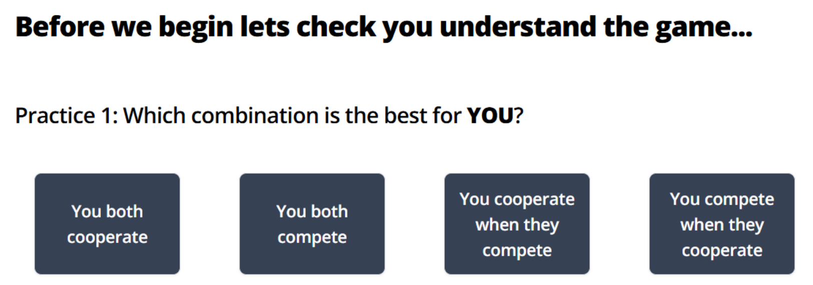


Understanding of the task was assessed at the beginning of the task by asking the best scenario for the participant (they compete, the opponent cooperates), the worst scenario for the participant (they cooperate, the opponent competes), and the best scenario for both players (they both cooperate).

In summary, participants make repeated decisions to either cooperate or compete against a computerized opponent. If both choose to cooperate, both are rewarded. If one competes while the other cooperates, both receive points, but the competitive player earns more. Participants also provide a confidence rating for each decision.

#### SHORT COGNITIVE BATTERY

To evaluate cognitive function, an automated battery (Thibaudeau E., Sauve G., Lavigne K., Raucher-Chéné D., 2023) of tasks, provided by the Lavigne lab and based on the MATRICS framework (project DOI: **10.17605/OSF.IO/PKSZJ**), will be administered at baseline, 1 week post treatment, 1 month, and 3 months post-treatment.

The main assessment domains are listed below:

- **Sustained Attention:** An attention test involves popping bubbles with specific attributes (i.e., letters). Participants should pop the bubble when the letter inside is not an "X" and not when the letter inside is an "X". This task assesses a sub-domain of attention: sustained attention.
- **Processing Speed - Symbol Coding:** A matching task which involves a number with its symbol. This task assesses processing speed.
- **Processing Speed - Trail making:** A linking task which involves connecting the dots in ascending order. This task assesses processing speed.
- **Verbal Fluency:** A speech task which involves saying as many words as possible that start with a certain letter or that fit within a certain category. This task records speech from participants' microphones and assesses phonemic (letter) and/or semantic (category) fluency.
- **Working Memory**: A memory test involves going through a sequence of dice rolls and remembering the dice faces and their temporal positions. This task requires people to match the die face with the same one that had a predefined number of rolls before it. This task assesses working memory.
- **Verbal Memory:** A memory test involves learning a list of words over three trials. This task records speech from participants' microphones and assesses immediate and delayed verbal memory recall and recognition.
- **Executive Function - Planning:** A puzzle task which involves matching three or more blocks of the same colour to clear the screen in a certain number of moves. This task assesses the planning sub-domain of executive function.

#### BIOPAC Sensor

During the computational task battery, heart rate and galvanic skin response will be measured using the BIOPAC sensor, a non-invasive device used in research and clinical settings to continuously record physiological signals, in order to index stress responsivity (Critchley, 2002; Kimhy et al., 2012).

### SUPPLEMENTARY MATERIAL 3 – DIGITAL PHENOTYPING MEASURES

#### Rationale for modality-specific hypotheses

Treatment-related clinical improvement is hypothesized to be accompanied by corresponding changes across complementary physiological, behavioral, and affective domains. The expected changes, and the evidence supporting each, are outlined below.

(1) Improved social cognition and attenuated physiological stress reactivity, operationalized via neurocomputational tasks and physiological monitoring (BIOPAC). This is grounded in evidence that non-invasive brain stimulation (NIBS) modulates social-emotional processing across neuropsychiatric populations - with a meta-analysis (36 studies, n=1486) showing a modest but significant effect on emotion processing, more pronounced with LDLPFC stimulation and facial emotion recognition tasks (Tsui et al., 2025). For stress reactivity, in patients with treatment-resistant melancholic depression a single HF-rTMS session over the left DLPFC attenuated HPA-axis cortisol reactivity (Baeken et al., 2009), and in patients with MDD, rTMS-related reductions in ACTH were associated with reductions in depressive symptoms over a full treatment course (Chen et al., 2022).

(2) More regular sleep-wake cycles and increased daytime physical activity, captured via Fitbit-based actigraphy. In patients with treatment-resistant depression, remission-inducing neuromodulation (ECT) has been associated with increased rest-activity levels and circadian amplitude (Winkler et al., 2014), and wearable-based activity/sleep monitoring has proven feasible as an outcome measure in TRD patients receiving rTMS specifically (Griffiths et al., 2022).

(3) Treatment-related changes in real-world behavioral patterns, indexed through passive smartphone-based sensing (LAMP application), based on evidence that passive digital phenotyping data track clinical treatment response over the course of TMS/TBS in TRD (Kelkar et al., 2023).

(5) Improved prosodic variability in speech, assessed via structured speech analysis, based on evidence in adults with major depression that acoustic-prosodic features (fundamental frequency, pause duration, speech rate) track depression severity and treatment response (Mundt et al., 2012).

#### Instruments

Fitbit, LAMP, and EMOCARE data will be collected for at least two weeks prior to treatment, in order to establish an individual baseline prior to intervention, and continuously throughout the treatment week and follow-up period.

##### Fitbit

Participants will wear a Fitbit device to passively monitor sleep, activity, and heart rate. These measures reflect circadian and behavioral domains that are frequently disrupted in CHR-P populations (Aledavood et al., 2017; Smets et al., 2018).

##### LAMP application

Participants will use an investigator-hosted version of the LAMP platform (Vaidyam et al., 2022), which integrates passive data collection, including mobility (geolocation) and phone usage patterns, with active ecological momentary assessments delivered via smartphone prompts. LAMP-derived passive sensing features have been associated with symptom severity and functional outcomes in psychiatric populations, providing objective proxies of social withdrawal and functional decline (Barnett et al., 2018; Henson et al., 2020).

##### Speech analysis

Speech data will be collected through collaboration with the Speech Bank (Québec Speech Bank Study) protocol, an existing initiative designed to collect speech samples from French and English-speaking individuals. Although originally developed for studying language in psychosis, the Speech Bank protocol consists of speech elicitation tasks - including free conversational speech, personal and health narratives, picture description tasks, storyboard-based storytelling, dream reports, and reading and recall tasks - that can be administered to participants who do not meet diagnostic criteria for psychosis. Speech samples will be collected as audio recordings during virtual sessions. To facilitate transcription, examiner's speech will be kept to a minimum, with nonverbal prompts used only when necessary, in accordance with the Québec Speech Bank protocol. Quantitative analysis of speech features - capturing prosody, speech rate, and coherence - has been shown to correlate with symptom dimensions relevant to psychosis, including thought disorder and negative and affective disturbances (Bedi et al., 2015; Corcoran et al., 2018; Cummins et al., 2015).

#### SUPPLEMENTARY MATERIAL 4 - TOLERABILITY AND FEASIBILITY ADAPTATIONS

Tolerability is managed through within-session intensity ramping and, where needed, flexible scheduling of sessions. If a participant is unable to tolerate stimulation at the target intensity, treatment may begin at a reduced intensity (up to 20% Maximum Stimulator Output (MSO) below target) and will then be gradually increased within sessions, using small stepwise increments (e.g., 2–3% MSO per train), until the prescribed target intensity is reached, typically by approximately the 10th train of the first session. This ramping strategy may also be applied on subsequent days if needed. Where the target intensity cannot be attained due to tolerability concerns, participants will be treated at the maximum tolerated intensity, and this will be recorded.

The standard course comprises 48 - 50 sessions, delivered as 8 - 12 sessions per treatment day over five consecutive days. Each participant's schedule is nonetheless flexible: sessions may be rescheduled as needed (e.g., due to tolerability, temporary unavailability, or logistical issues), at the discretion of the supervising physician, provided the full course is completed within two weeks of treatment start. Interrupted sessions with incomplete pulse delivery will be considered compromised and counted as missed. Sessions not completed within two weeks of treatment start, or fewer than 8 or more than 12 sessions delivered on a single day, will be recorded as protocol deviations; these participants will continue treatment and follow-up as usual.

At the study level, the number of daily sessions will be reviewed after each batch of five participants. If consistent patterns indicate that 10 sessions per day is too intense for this population, the number of daily sessions may be reduced from 10 to 8, or to 6 if needed, with the remaining sessions moved to the second week to preserve total pulse dose.
